# Validation of the CARG chemotherapy toxicity tool in a Dutch multicenter cohort of older patients with cancer

**DOI:** 10.64898/2026.12.02.26369469

**Authors:** Willeke G. van der Plas-Krijgsman, Julia N. Wolbink, Yara van Holstein, Joosje Baltussen, Marloes G.M. Derks, Anna Uit den Boogaard, Stella Trompet, Cynthia Holterhues, Geert Labots, Marije Slingerland, Frederiek van den Bos, Simon P. Mooijaart, Gerrit-Jan Liefers, Nienke A. de Glas, Johanneke E.A. Portielje

## Abstract

**Background:** Older patients with cancer are at risk of experiencing severe chemotherapy-related toxicity. The Cancer and Aging Research Group (CARG) toxicity tool was developed in the United States to predict grade ≥3 chemotoxicity in older adults. The aim of this study was to validate the CARG toxicity tool in a Dutch cohort of older patients treated with chemotherapy.

**Methods:** Patients aged ≥70 years with a solid tumor and scheduled for chemotherapy were included between December 2015 and August 2021. The predicted risk of chemotoxicity was calculated using the CARG score. Occurrence of grade 3-5 toxicity was obtained from medical charts. Calibration was evaluated by comparing observed versus predicted toxicity across risk groups and composing calibration plots. Discrimination was assessed by calculating the area under the receiver-operating curve (AUC).

**Results:** 154 patients were included with a median age of 74 years (IQR 72.0-77.0). Observed grade 3-5 toxicity rates across the low-, intermediate- and high-risk categories were 42.9%, 50.0% and 55.3%, compared with predicted risks of 30%, 52% and 83%, respectively. The Calibration plot showed deviation from the ideal line. The AUC was 0.56 (95% CI 0.47-0.65).

**Conclusion:** In this Dutch cohort of older patients with cancer, the CARG toxicity tool showed limited calibration and poor discrimination, with observed toxicity rates across risk categories differing less than predicted. These findings question its generalizability to the Dutch population and warrant further external validation.

## Introduction

Due to the ageing of the population, the number of older patients with cancer continues to increase. Currently, over 50% of all newly diagnosed cancer patients are aged 70 years or older.^1^ Despite these demographic changes, there is no clear consensus on evidence-based treatment decision making in the field of geriatric oncology, as older patients remain underrepresented in clinical trials.^2^ Guidelines for treatment decision making in older patients with cancer state that an individualized approach is essential, given the wide variety in general health status, frailty and fitness within this population, as well as differences in patient preferences.^3^

To determine the best possible treatment for each patient, it is important to weigh the expected benefits of treatment in terms of survival and recurrence against the potential risks of side effects. Older patients with cancer experience higher rates of chemotherapy toxicity and mortality than younger patients with cancer^4^. It is therefore crucial to identify patients at high risk of developing adverse events during treatment, since these can lead to increased hospital admissions, decreased quality of life and functional decline.^5^ Early identification of patients at risk of severe adverse events could help prevent overtreatment or inform preventive measures, such as upfront dose reduction. Conversely, identifying patients at low risk of developing chemotoxicity could help reduce undertreatment by preventing treatment from being withheld based on a patient’s chronological age alone.^6^

The American Society of Clinical Oncology (ASCO) strongly recommends the use of geriatric assessment (GA)-based tools to identify patients with an increased risk of chemotoxicity, such as the Cancer and Aging Research Group (CARG) toxicity tool.^7^ This tool was developed for older patients with solid tumors to identify those at risk for grade 3 or higher toxicity, using both tumor- and patient-related predictors derived from a geriatric assessment. The tool was developed and externally validated in the USA and showed reasonable discrimination, with an area under the receiver-operating curve (AUC) of 0.72 in the development cohort and 0.65 in the validation cohort.^8^

Dutch studies have demonstrated that grade 3-5 toxicity occurs frequently in older patients treated with chemotherapy.^9,10^ These findings highlight the need for a reliable tool to predict chemotherapy toxicity in this population. However, differences in populations, guidelines and treatment practices between continents and countries^11^ may affect the performance of prediction tools. To date, the CARG toxicity tool has not been validated in a Dutch cohort of older people with cancer. Therefore, the aim of this study was to validate the CARG toxicity tool in a Dutch multicenter cohort of older patients who received chemotherapy.

## Methods

### Study design

This multicenter cohort study was conducted in two Dutch hospitals: Leiden University Medical Center (LUMC, Leiden) and Haga Hospital (The Hague). Data were collected in the context of the Triage Elderly Needing Treatment (TENT) study^12^, which investigates associations between geriatric characteristics and treatment outcomes relevant to older patients receiving intensive treatment. The study was approved by the Medical Ethics Committee of the LUMC (ID number NL53575.058.15). Patients provided written informed consent or a certificate of no objection was issued.

### Patients

Eligible patients were aged ≥70 years, diagnosed with any type of solid tumor, and were scheduled to receive chemotherapy with curative or palliative intent between December 2015 and August 2021. Exclusion criteria were hematological cancers, concurrent radiotherapy, and inability to read and understand Dutch.

### CARG toxicity tool assessment

During routine geriatric frailty screening, the CARG score was calculated using the 11 predictive variables of the CARG toxicity tool (**Table A.1**). Total scores ranged from 0 to 23 points and were categorized according to Hurria et al^8^ as low (0-5), Intermediate (6-9), and high risk (10-23).

Since the tool was not part of standard care and had not previously been validated in the Netherland, the scores were recorded for research purposes only and were not used to guide treatment decisions.

Patients scheduled to receive chemotherapy between December 2015 and August 2021 were included, however prospective assessment of the CARG toxicity tool only occurred between February 2019 and August 2021. For patients whose CARG scores were not assessed prospectively, baseline geriatric assessment data were utilized to calculate substitute CARG scores using three proxy items from the geriatric assessment.

The item ‘ability to take own medicine’ from the Lawton Instrumental Activities of Daily Living (IADL) assessment^20^ was used as a proxy. The response option “responsible for their own medication” was classified as the CARG response option “without help”. The response options “has to be prepared” and “incapable of doing it alone” were classified as “with some help / unable”.

The item ‘limitation in walking one block’ from the Mini Nutritional Assessment Short Form (MNA-SF) ^18^ was also used as a proxy. The response option “goes out” was classified as the CARG response option “not limited at all”. The response options “bed or chair bound” or “able to get out of bed/chair but does not get out” were classified as “somewhat limited / limited a lot”.

Lastly, the item ‘interference of social activities due to physical or emotional problems’ from the EuroQol 5 dimensions questionnaire (EQ-5D-3L)^21^ was used as a proxy. The response option “I have no problems with performing my usual activities” was classified as the CARG response option “limited none of the time / a little of the time”. The response options “I have some problems with performing my usual activities” and “I am unable to perform my usual activities” were classified as “limited some of the time / most of the time / all of the time”).

To evaluate the reliability of these substitutions, item-level concordance between direct CARG responses and proxy items was assessed within a subset of patients who completed both instruments.

### Primary and secondary endpoints

The primary endpoint was the occurrence of grade 3-5 toxicity, defined according to the National Cancer Institute (NCI) Common Terminology Criteria for Adverse Events (CTCAE), version 5.0.^22^ Toxicity was documented in the medical charts by the treating oncologists at each pre-cycle visit and during unplanned hospital presentations or admissions. Two physicians (WK and YH) independently extracted and reviewed medical charts, documenting the highest toxicity grade observed during the entire course of chemotherapy. In cases of disagreement, a third physician (JP) was consulted. A minimal follow-up of two months was required for inclusion in the study.

Secondary endpoints were early treatment withdrawal, dose reduction during treatment at the treating clinician’s discretion, unplanned hospital admission and mortality within two months after treatment initiation.

### Statistical analyses

Primary and secondary toxicities were evaluated as proportions across the cohort.

### Calibration

Calibration was assessed by comparing the CARG-predicted toxicity risks of 30%, 52%, and 83% for the low-, intermediate-, and high-risk groups, respectively, with observed toxicity proportions. Observed proportions with 95% confidence intervals and absolute differences between observed and predicted risks (percentage points) were calculated. Subsequently, calibration was visualized in a calibration plot and an overall observed/expected (O/E) ratio was calculated.

### Discrimination

Discriminative performance of the CARG toxicity tool was assessed using Receiver-Operating Characteristic (ROC) curve analysis, with the total CARG score as a continuous predictor. The AUC and its 95% CI were calculated.

### Exploratory analyses

Exploratory analyses described the number of patients, observed toxicity proportion, and corresponding category-based predicted probability for each individual CARG score (**Appendix**).

### Statistical software

All analyses were performed using IBM SPSS Statistics version 25 and R version 4.5.0 (The R Foundation, Vienna, Austria).

## Results

### Patient characteristics

Baseline characteristics are presented in **Table 1** and **Table A.2**. A total of 154 patients were included in the analyses. For 64 patients without a prospectively assessed CARG score, missing items were substituted using proxy items from the geriatric assessment, as described in the methods.

**Table 1:** Baseline characteristics.

|  | ***n*** | **(%)** | **CARG points** |
|---|---|---|---|
| **Total** | 154 | (100) |  |
| **Sex** |  |  |  |
| Male | 94 | (61.0) |  |
| Female | 60 | (39.0) |  |
| **Age** |  |  |  |
| < 72 years | 36 | (23.4) |  |
| ≥ 72 years | 118 | (76.6) | +2 points |
| **Cancer type** |  |  |  |
| Other | 44 | (28.6) |  |
| Gastro-intestinal or Genitourinary | 110 | (71.4) | +2 points |
| **Upfront dose reduction** |  |  |  |
| Yes | 52 | (33.8) |  |
| No | 102 | (66.2) | +2 points |
| **Number of drugs** |  |  |  |
| Single-agent chemotherapy | 58 | (37.7) |  |
| Polychemotherapie | 96 | (62.3) | +2 points |
| **Hemoglobin** |  |  |  |
| Normal Hb ≥ 6.83 mmol/L (male) / ≥ 6.21 mmol/L (female) | 130 | (84.4) |  |
| Low Hb < 6.83 mmol/L (male) / < 6.21 mmol/L (female) | 24 | (15.6) | +3 points |
| **Creatinine clearance** |  |  |  |
| Normal ≥ 34 mL/min | 149 | (96.8) |  |
| Low < 34 mL/min | 5 | (3.2) | +3 points |
| **Hearing** |  |  |  |
| Excellent / good | 94 | (61.0) |  |
| Fair / poor / totally deaf | 60 | (39.0) | +2 points |
| **Number of falls within 6 months** |  |  |  |
| 0 | 127 | (82.5) |  |
| ≥1 | 27 | (17.5) | +3 points |
| **Ability to take own medicine** |  |  |  |
| Without help | 9 | (5.8) |  |
| With some help / unable | 145 | (94.2) | +1 points |
| **Limitation in walking one block** |  |  |  |
| Not limited at all | 46 | (29.9) |  |
| Somewhat limited/limited a lot | 108 | (70.1) | +2 points |
| **Interference of social activities** |  |  |  |
| Limited none of the time/ a little of the time | 44 | (28.6) |  |
| Limited some of the time/ most of the time / all of the time | 110 | (71.4) | +1 points |

The median age was 74.0 years (IQR 72.0-77.0), and 39% were female. Gastro-intestinal (47%) and genitourinary (24%) tumors were the most common cancer types, and 61% of patients had metastatic disease. Almost two-thirds received a polychemotherapy regimen (62%), and 34% received an upfront dose reduction.

Validation of proxy item substitution among patients with complete data showed high concordance with direct CARG items, agreement was 98% for medication management (42/43), 87% for walking one block (41/47), and 87% for interference with social activities (37/43).

### Chemotherapy toxicity and secondary outcomes

Grade 3-5 toxicity occurred in 78 patients (51%) during chemotherapy (**Table 2**). Hematological and non-hematological toxicities were reported in 22% and 36% of patients, respectively; these categories were not mutually exclusive. The most frequent reported hematological toxicities were neutropenia (16.2%) and anemia (6.5%), whereas electrolyte disorders (9.1%) and fatigue (5.8%) were the most frequent non-hematological toxicities (**Figure A.1**). The majority of recorded toxicity events were grade 3 toxicities (39%), and no grade 5 toxicities were reported.

**Table 2:** Toxicity and secondary outcomes.

|  | ***n*** | **(%)** |
|---|---|---|
| **Grade 3-5 toxicity** |  |  |
| No | 76 | (49.4) |
| Yes | 78 | (50.6) |
| - Grade 3 | 61 | (39.6) |
| - Grade 4 | 17 | (11.0) |
| - Grade 5 | 0 | (0.0) |
| **Hematological toxicity** |  |  |
| No | 120 | (77.9) |
| Yes | 34 | (22.1) |
| **Non-hematological toxicity** |  |  |
| No | 99 | (64.3) |
| Yes | 55 | (35.7) |
| **Unplanned dose reduction** |  |  |
| No | 87 | (56.5) |
| Yes | 67 | (43.5) |
| **Dose delay** |  |  |
| No | 110 | (71.4) |
| Yes | 44 | (28.6) |
| **Early discontinuation** |  |  |
| No | 74 | (48.1) |
| Yes | 80 | (51.9) |
| **Reason for early discontinuation** |  |  |
| Treatment toxicity | 38 | (47.5) |
| Tumor progression | 33 | (41.3) |
| Patient preference | 1 | (1.3) |
| Other | 8 | (10.0) |
| **Hospital admission <2 months after treatment initiation** |  |  |
| No | 119 | (77.3) |
| Yes | 35 | (22.7) |

Unplanned dose reduction and treatment delays occurred in 44% and 29% of patients, respectively (**Table 2**). Early treatment withdrawal occurred in 52% patients, primarily due to toxicity (48%) or tumor progression (41%). A total of 23% of patients were hospitalized within two months after treatment initiation and 5% died within two months due to tumor progression. No deaths due to chemotherapy toxicity were reported.

### Model performance

Of the 154 included patients, 14%, 56%, and 30% were classified as having low, intermediate, and high CARG toxicity risk, respectively (**Table 3**). In the low-risk group, the predicted toxicity risk was 30%, compared with an observed rate of 42.9% (95% CI: 21.8-66.0%), corresponding to an underestimation of 12.9 percentage points. In the intermediate-risk group, the predicted risk was 52%, while the observed rate was 50.0% (95% CI: 39.0-61.0%), a difference of -2.0 percentage points. In the high-risk group, the predicted risk was 83%, whereas the observed rate was 55.3% (95% CI: 40.1-69.8%), corresponding to an overestimation of 27.7 percentage points.

**Table 3:** Calibration of the CARG toxicity tool across risk categories.

| **CARG Risk Group (score)** | **Patients (*n*)** | **Toxicity Events (*n*)** | **Predicted Toxicity (%)** | **Observed Toxicity (%) (95% CI)** | **Absolute Difference** |
|---|---|---|---|---|---|
| Low (0–5) | 21 | 9 | 30.0 | 42.9 (21.8 – 66.0) | 12.9 |
| Intermediate (6–9) | 86 | 43 | 52.0 | 50.0 (39.0 – 61.0) | -2.0 |
| High (10–18) | 47 | 26 | 83.0 | 55.3 (40.1 – 69.8) | -27.7 |

Visual inspection of the calibration plot indicated discrepancies between predicted and observed risks across the risks spectrum (**Figure 1**). The overall O/E-ratio was 0.866, indicating fewer toxicity events occurred than expected overall.

**Figure 1:**
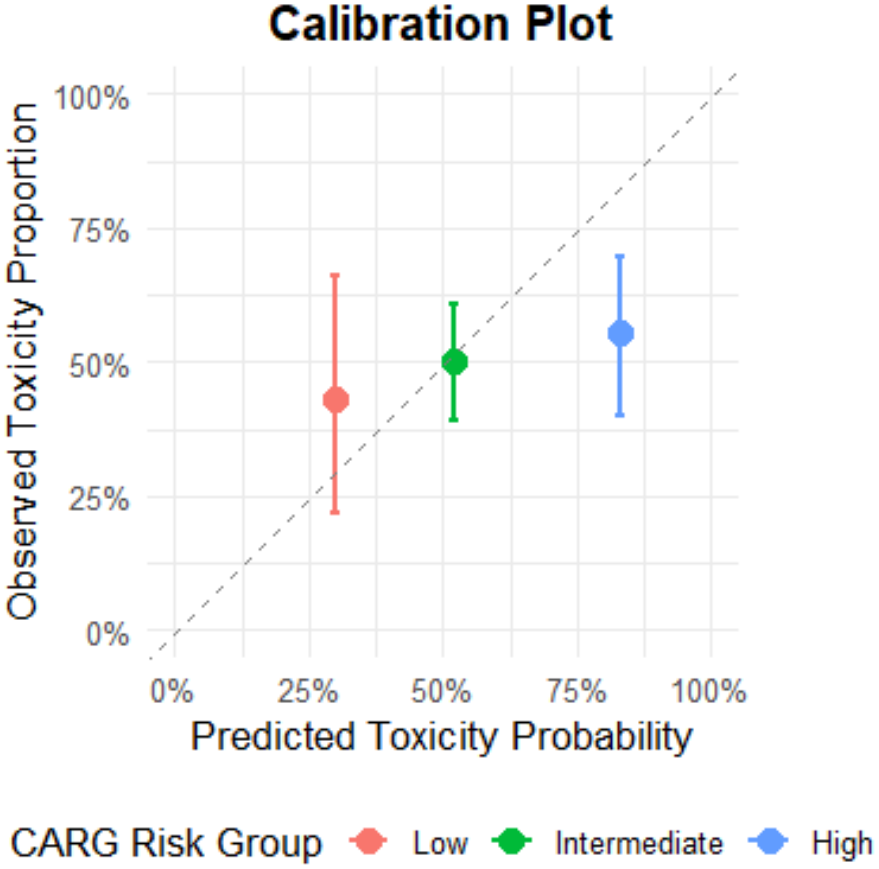
Calibration of predicted and observed chemotherapy toxicity by CARG risk group. Points represent the observed proportion of patients experiencing grade ≥3 toxicity in each CARG risk group, with error bars indicating 95% confidence intervals. The dashed diagonal line represents perfect calibration.

The CARG score showed poor discrimination for grade 3-5 toxicity, with an AUC of 0.560 (95% CI: 0.470-0.651) (**Figure 2**). Indicating the CARG toxicity tool generally did not assign higher scores to patients who developed toxicity, than patients who did not develop toxicity.

**Figure 2:**
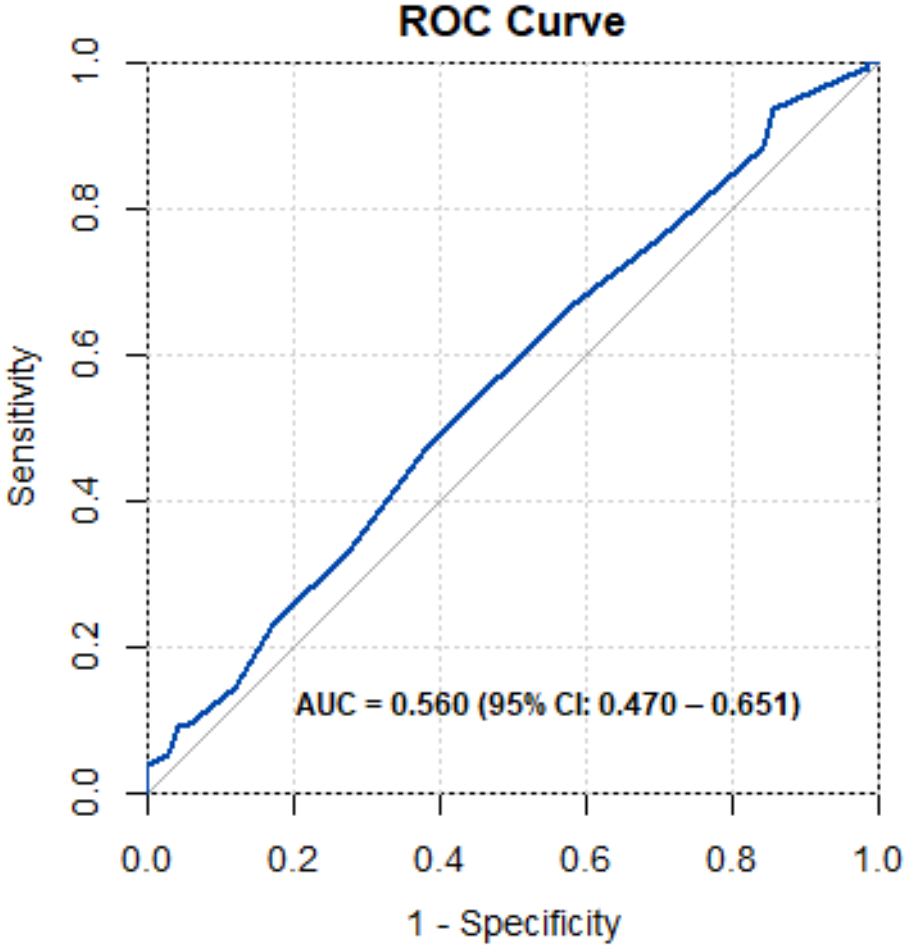
Receiver operating characteristic (ROC) curve for the CARG score as a continuous predictor of grade 3–5 toxicity.

### Exploratory analyses

The distribution of individual CARG scores was sparse at the extremes, with only one patient represented at each of scores 0, 2, 3, 13, 16, 17, and 18 (**Table A.3**). Within more densely represented score ranges, observed toxicity rates did not increase consistently with increasing scores. For example, the observed toxicity rate was 50.0% at score 10, 63.6% at score 11, and 44.4% at score 12. These findings illustrate the variability in observed toxicity rates at individual score levels, although estimates at sparsely represented scores are imprecise.

## Discussion

In this external validation study, the CARG toxicity tool showed limited calibration and poor discrimination. Although observed grade 3-5 toxicity rates increased across the low-, intermediate- and high-risk categories, the gradient was considerably narrower than predicted by the original model. Observed toxicity rates were 42.9%, 50.0% and 55.3%, compared with predicted risks of 30%, 52% and 83%, respectively. The model underestimated toxicity risk in the low-risk group and substantially overestimated risk in the high-risk group, while predictions for the intermediate-risk group were relatively accurate. The AUC of 0.56 (95% CI 0.47-0.65) further indicated poor ability to distinguish patients who developed severe toxicity from those who did not. These findings suggest that the CARG toxicity tool did not adequately separate patients according to their observed toxicity risk in this Dutch cohort.

Several previous external validations have also reported limited performance of the CARG toxicity tool. Moth et al. found no significant differences in toxicity rates across risk categories in an Australian cohort, with observed rates of 58%, 47% and 58% and an AUC of 0.52.^24^ Similarly, Frelaut et al. reported an AUC of 0.55 in a French prospective cohort,^27^ while a Canadian study of patients with metastatic prostate cancer found no significant differences in toxicity across risk categories.^29^ In contrast, other studies have reported more favorable performance. In the original external validation in a USA cohort, toxicity rates increased across the low-, intermediate- and high-risk categories (37%, 62% and 70%, respectively), with an AUC of 0.65.^8^ An Asian cohort reported an AUC of 0.74, while a Chinese cohort of patients with lung cancer demonstrated significantly increasing toxicity rates across risk categories.^23,26^

Differences in performance between studies may partly relate to how the CARG toxicity tool categorizes patients. The tool assigns patients to three predefined risk categories (low = 0-5, Intermediate = 6-9, and high risk = 10-23), with the same predicted toxicity risk assigned to all patients within each category. However, patients within a category may still differ in their actual toxicity risk depending on their individual scores. Consequently, the observed toxicity rate within each category depends on the distribution of individual scores, which may differ substantially between cohorts due to differences in patient selection and treatment practices. Importantly, in the present study, the AUC was calculated using individual CARG scores rather than the three predefined risk categories. Therefore, differences in within-category score distributions between the original and validation cohorts did not directly affect discrimination through categorization itself. Nevertheless, differences in patient characteristics, the overall distribution of individual scores and the relationship between CARG scores and toxicity may still influence discrimination across cohorts.

Several differences in population characteristics, case mix, and treatment practices may help explain the limited model performance observed in this study. First, the present study included only patients aged 70 years or older, whereas the original cohort also included patients aged 65-69 years. This reflects the source population, as data were collected within the TENT study, which excludes patients younger than 70 years. Excluding this younger subgroup likely reduced the representation of relatively fit patients at the lower end of the risk spectrum, shifting baseline risk upward in the low-risk group. This effect was likely further compounded by the small sample size of this subgroup (*n*=21), where a difference of just two or three events substantially alters the observed percentage.

Second, differences in case mix may have contributed to the difference in predictive performance. Gastrointestinal and genitourinary tumors accounted for a larger proportion of patients in the present cohort than in the original cohort (47% versus 27% and 24% versus 10%, respectively), whereas lung cancer was less common (7% versus 29%).^8^ Because different tumor types are associated with distinct treatment regimens and baseline toxicity profiles, shifts in tumor distribution can alter the relationship between predicted and observed risk across cohorts. In addition, because having a gastrointestinal or genitourinary tumor adds two points in the CARG scoring algorithm, this high prevalence potentially shifted a large proportion of this study cohort toward higher scores, resulting in fewer patients at the lower end of the risk spectrum.

Third, substantial differences in clinical decision-making and treatment intensity between the Netherlands and the USA likely attenuated toxicity rates, particularly in the high-risk group. In the Netherlands, chemotherapy may be more readily withheld in older adults with substantial frailty and high risk of toxicity than in the USA. Consequently, older adults with high CARG scores who receive chemotherapy in Dutch practice may represent a more heavily selected population than those in the original USA cohort. Consistent with this selective approach, few patients in the study cohort had very high CARG scores: only one patient each scored 16, 17 and 18, and none scored 19-23. Moreover, supportive care and dose modifications likely blunted expected toxicity. Upfront dose reductions were more frequent in this cohort than in the original study by Hurria et al. (34% versus 24%),^8^ acting as a preventive intervention against severe toxicity in frail patients. In addition, unplanned dose reductions occurred in 43.5% of patients during treatment, reflecting active clinical management that may have prevented lower-grade toxicities from escalating to grade 3-5 events.

### Strengths and limitations

To our knowledge, this is the first validation study of the CARG toxicity tool in a Dutch population. The multicenter design included older patients with a range of solid tumors receiving chemotherapy in routine clinical practice. Assessing both calibration and discrimination provided complementary insights into the tool’s performance. Although the CARG score was not assessed prospectively in all patients, using validated proxy variables from the geriatric assessment enabled the inclusion of 64 additional patients. These proxy variables showed good concordance with the original items when both measurements were available, supporting the validity of this approach.

The study also has limitations. The modest sample size (*N*=154), particularly the small low-risk group (*n*=21), limited the precision of the estimates. In addition, sparse representation at the extremes of the CARG score restricted the assessment of the relationship between individual scores and toxicity across the full score range. The study included only two Dutch hospitals, which may limit generalizability to other centers. Finally, toxicity outcomes were retrospectively ascertained from clinical records and may have been underreported or inconsistently graded.

### Implications

The findings of this study have implications for the use of the CARG toxicity tool in treatment discussions. Applying the original predicted probabilities in Dutch clinical practice could potentially overestimate toxicity risk in patients classified as high risk and underestimate risk in those classified as low risk. Furthermore, the poor discrimination indicates that individual CARG scores may not reliably distinguish patients who will and will not develop severe toxicity. The score should therefore be interpreted alongside other relevant factors, including patient characteristics, geriatric assessment findings, comorbidities, functional status, the planned treatment regimen, and patients’ goals and wishes, rather than used in isolation to guide chemotherapy decisions.

Further validation in larger Dutch cohorts is needed to assess the reproducibility of this study’s findings. Additionally, given the variation in performance reported across validation studies, an individual participant data meta-analysis could help identify sources of heterogeneity in predictive accuracy and determine whether the model requires recalibration or updating for specific clinical settings.

## Conclusion

In this multicenter Dutch cohort of older patients with cancer, the CARG toxicity tool showed limited calibration and poor discrimination. Although observed toxicity rates increased across risk categories, the gradient was considerably narrower than predicted by the original model. These findings suggest that the original risk estimates may not be directly transferable to the Dutch population. Further validation in larger, independent cohorts is needed to confirm these findings and determine how to improve the tool’s predictive performance.

## Declaration

### Data availability statement

The dataset generated during and/or analyzed during the current study is not publicly available due to participant privacy but is available from the corresponding author upon reasonable request.

### Ethics approval

This study was approved by the Medical Ethics Committee of the LUMC (ID number NL53575.058.15).

### Declaration of generative AI and AI-assisted technologies

During the preparation of this work the author(s) used Gemini to assist in writing R/codes and ChatGPT in order to improve language and readability of the text. After using this tool/service, the author(s) reviewed and edited the content as needed and take(s) full responsibility for the content of the published article.

### CRediT authorship contribution statement

**Willeke G. van der Plas-Krijgsman:** Data curation, Formal analysis, Methodology, Visualization, Writing – original draft. **Julia N. Wolbink:** Formal analysis, Methodology, Visualization, Writing – original draft. **Yara van Holstein:** Data curation, Project administration, Writing – review & editing. **Joosje Baltussen:** Data curation, Formal analysis, Project administration, Writing – review & editing. **Marloes G.M. Derks:** Writing – review & editing. **Anna Uit den Boogaard:** Project administration, Writing – review & editing. **Stella Trompet:** Writing – review & editing. **Cynthia Holterhues:** Project administration, Writing – review & editing. **Geert Labots:** Project administration, Writing – review & editing. **Marije Slingerland:** Project administration, Writing – review & editing. **Frederiek van den Bos:** Supervision, Writing – review & editing. **Simon P. Mooijaart:** Writing – review & editing. **Gerrit-Jan Liefers:** Conceptualization, Methodology, Writing – review & editing. **Nienke A. de Glas:** Conceptualization, Formal analysis, Methodology, Supervision, Writing – review & editing. **Johanneke E.A. Portielje:** Conceptualization, Methodology, Supervision, Writing – review & editing.

## Acknowledgments

The authors thank Zeynab Soroush for assistance in data collection during her internship.

