## Appendix for "Validation of the CARG chemotherapy toxicity tool in a Dutch multicenter cohort of older patients with cancer"

**Table A.1: CARG prediction tool for chemotherapy toxicity[1] (a) English and (b) Dutch version.**

**a**

| Variable | Value | Score |
| --- | --- | --- |
| **Age of patient** | ≥ 72 years | 2 |
| | < 72 years | 0 |
| **Cancer type** | Gastrointestinal or Genitourinary | 2 |
| | Other cancer types | 0 |
| **Planned chemotherapy dosage** | Standard dose | 2 |
| | Dose reduced upfront | 0 |
| **Planned number of chemotherapy drugs** | Polychemotherapy | 2 |
| | Monochemotherapy | 0 |
| **Hemoglobin** | < 6.83 mmol/L (male), < 6.21 mmol/L (female) | 3 |
| | ≥ 6.83 mmol/L (male), ≥ 6.21 mmol/L (female) | 0 |
| **Creatinine clearance (calculated with Jeliffe using ideal weight)** | < 34 mL/min | 3 |
| | ≥ 34 mL/min | 0 |
| **How is your hearing (with hearing aid, if needed)?** | Fair/ poor/ totally deaf | 2 |
| | Excellent/ good | 0 |
| **Number of falls in past 6 months** | ≥ 1 | 3 |
| | None | 0 |
| **Can you take your own medicine?** | With some help / unable | 1 |
| | Without help | 0 |
| **Does your health limit you in walking one block?** | Somewhat limited/limited a lot | 2 |
| | Not limited at all | 0 |
| **During the past 4 weeks, how much of the time has your physical health or emotional problems interfered with your social activities, like visiting with friends, relatives, etc.?** | Limited some of the time/ most of the time / all of the time | 1 |
| | Limited none of the time/ a little of the time | 0 |

**b**

| | | |
|---|---|---|
| **Leeftijd** | ≥ 72 jaar | 2 |
| | < 72 jaar | 0 |
| **Tumor type** | Gastrointestinaal of urogenitaal | 2 |
| | Overige tumortypes | 0 |
| **Geplande chemotherapie dosering** | Standaard dosering | 2 |
| | Upfront dosisreductie | 0 |
| **Gepland aantal chemotherapie middelen** | Polychemotherapie | 2 |
| | Mono chemotherapie | 0 |
| **Hemoglobine** | < 6.83 mmol/L (man), < 6.21 mmol/L (vrouw) | 3 |
| | ≥ 6.83 mmol/L (man), ≥ 6.21 mmol/L (vrouw) | 0 |
| **Kreatinine klaring** | < 34 mL/min | 3 |
| | ≥ 34 mL/min | 0 |
| **Hoe is uw gehoor (mag met apparaten)?** | Redelijk / slecht / geheel doof | 2 |
| | Uitstekend / goed | 0 |
| **Bent u in de laatste 6 maanden gevallen?** | Ja | 3 |
| | Nee | 0 |
| **Kunt u zelfstandig uw medicijnen innemen?** | Met enige hulp / onmogelijk | 1 |
| | Zonder hulp | 0 |
| **Beperkt uw gezondheid u om van de parkeergarage naar deze poli te lopen?** | Een beetje / ja | 2 |
| | Nee | 0 |
| **Belemmerde uw gezondheid in de afgelopen 4 weken uw sociale leven?** | Soms / vaak / altijd | 1 |
| | Nauwelijks / niet | 0 |

#### Citation


1. Hurria A, Mohile S, Gajra A, et al. Validation of a Prediction Tool for Chemotherapy Toxicity in Older Adults With Cancer. *J Clin Oncol* 2016; **34**(20): 2366-71.

### Table A.2: Additional characteristics of the study population

| | *n* | (%) |
| --- | --- | --- |
| **Total** | 154 | (100) |
| **Sex** | | |
| Male | 94 | (61.0) |
| Female | 60 | (39.0) |
| **Age (years)** | | |
| 70-74 | 80 | (51.9) |
| 75-79 | 54 | (35.1) |
| 80-84 | 19 | (12.3) |
| ≥85 | 1 | (0.6) |
| **Tumor type** | | |
| Gastro-intestinal | 73 | (47.4) |
| Gynaelogic | 19 | (12.3) |
| Genitourinary | 37 | (24.0) |
| Lung | 11 | (7.1) |
| Breast | 8 | (5.2) |
| Other | 6 | (3.9) |
| **Stage** | | |
| I | 6 | (3.9) |
| II | 15 | (9.7) |
| III | 29 | (18.8) |
| IV | 94 | (61.0) |
| Unknown | 10 | (6.5) |
| **G8** | | |
| Normal > 14 | 40 | (26.0) |
| Impaired ≤ 14 | 108 | (70.1) |
| Unknown | 6 | (3.9) |
| **6CIT** | | |
| Normal < 8 | 134 | (87.0) |
| Impaired ≥ 8 | 18 | (11.7) |
| Unknown | 2 | (1.3) |
| **MNA** | | |
| Well-nourished | 37 | (24.0) |
| (Risk of) malnutrition | 70 | (45.5) |
| Unknown | 47 | (30.5) |
| **ADL** | | |
| Independent | 95 | (61.7) |
| Dependent ≥ 1 activity | 15 | (9.7) |
| Unknown | 44 | (28.6) |
| **IADL** | | |
| Independent | 70 | (45.5) |
| Dependent ≥ 1 activity | 36 | (23.4) |
| Unknown | 48 | (31.2) |

| | | |
|---|---|---|
| **CCI** | | |
| 0 | 61 | (39.6) |
| 1 | 49 | (31.8) |
| ≥2 | 44 | (28.6) |
| **Polypharmacy** | | |
| < 5 medication | 63 | (40.9) |
| ≥ 5 medications | 91 | (59.1) |

**Table A.3: Observed and predicted chemotherapy toxicity by individual CARG score.**

| CARG Score | Predicted Risk (%) | Patients (n) | No Toxicity (n) | Toxicity Events (n) | Observed Toxicity (%) |
|---|---|---|---|---|---|
| 0 | 30.0 | 1 | 1 | 0 | 0.0 |
| 1 | | 0 | — | — | — |
| 2 | | 1 | 0 | 1 | 100 |
| 3 | | 1 | 1 | 0 | 0.0 |
| 4 | | 13 | 9 | 4 | 30.8 |
| 5 | | 5 | 1 | 4 | 80.0 |
| 6 | 52.0 | 21 | 11 | 10 | 47.5 |
| 7 | | 16 | 9 | 7 | 43.8 |
| 8 | | 30 | 15 | 15 | 50.0 |
| 9 | | 19 | 8 | 11 | 57.9 |
| 10 | 83.0 | 16 | 8 | 8 | 50.0 |
| 11 | | 11 | 4 | 7 | 63.6 |
| 12 | | 9 | 5 | 4 | 44.4 |
| 13 | | 1 | 1 | 0 | 0.0 |
| 14 | | 4 | 1 | 3 | 75.0 |
| 15 | | 3 | 2 | 1 | 33.3 |
| 16 | | 1 | 0 | 1 | 100 |
| 17 | | 1 | 0 | 1 | 100 |
| 18 | | 1 | 0 | 1 | 100 |
| 19–23 | | 0 | — | — | — |
| Total | | 154 | 76 | 78 | 50.6 |

**Figure A.1: Observed chemotherapy-related grade 3-5 adverse events**

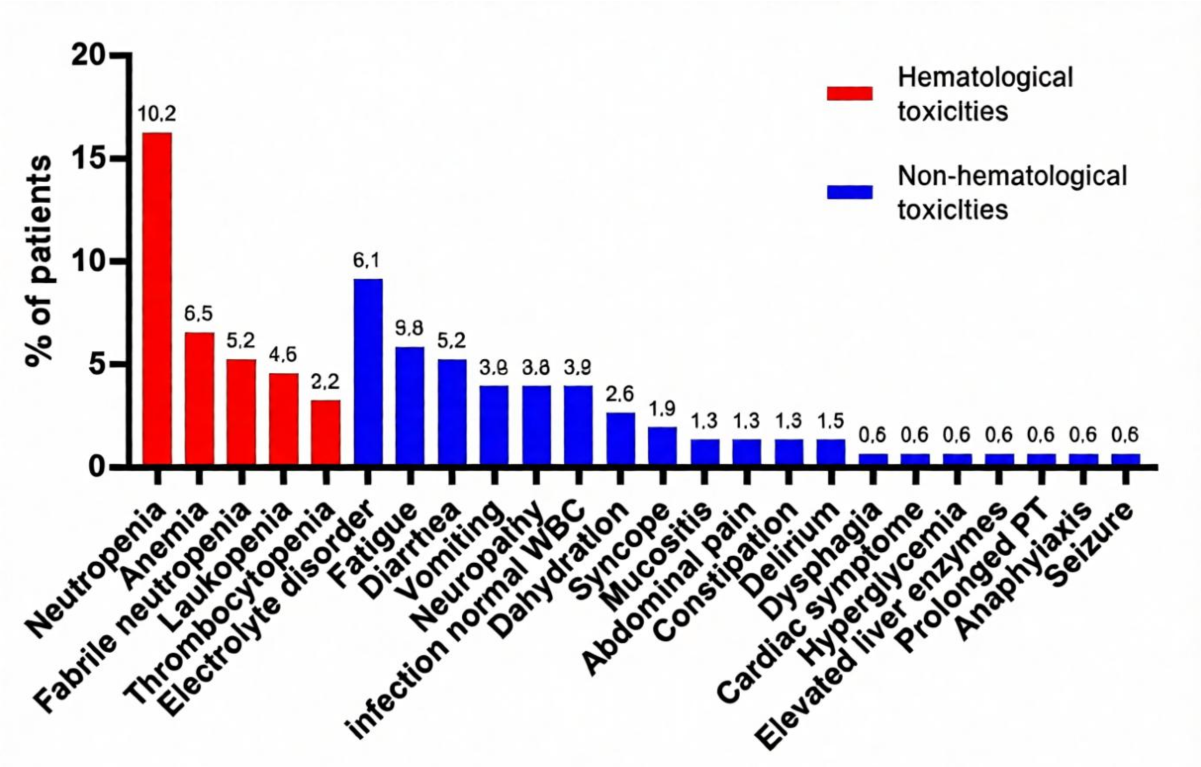


*Data are presented as percentages of the total study population. Abbreviations: WBC, white blood cells; PT, prothrombin time.*
